# Area-Level Social Deprivation, Gaps in Cardiology Care, and Mortality in Adults with Congenital Heart Disease: Insights From the CHI-RON Study

**DOI:** 10.64898/2026.11.30.26369341

**Authors:** Jamie L. Jackson, Rittal Mehta, Rose Y. Hardy, Keila N. Lopez, Arwa Saidi, Lindsey Rudov, Ruth Phillippi, Sneha Saraf, Anushree Agarwal, Dan G. Halpern, Roni Jacobsen, Ronald Kanter, Matthew Lewis, Adam Lubert, Emily Ruckdeschel, Satinder Sandhu, Harsimran Singh, Thomas Young, Ali Zaidi, Mark Roeder, Scott Leezer, Thomas Carton, Anitha S. John

## Abstract

**Background:** Social drivers of health are increasingly recognized as important determinants of health outcomes, including access to care and mortality, among adults with congenital heart disease (CHD).

**Objectives:** To determine whether area-level social deprivation is associated with mortality and gaps in guideline-recommended cardiology care among adults with CHD.

**Methods:** We conducted a multicenter observational study using the CHI-RON cohort of adults with moderate or complex CHD from 13 National Patient-Centered Clinical Research Network (PCORnet®) clinical sites between 2015 and 2020. Area-level social disadvantage was assessed using the Social Deprivation Index (SDI). Outcomes were all-cause mortality and being out of recommended cardiology care, defined as not cardiology visits within 2 years for complex or 3 years for moderate CHD. Multivariable mixed-effects logistic regression models adjusted for age, sex, CHD complexity, and care center.

**Results:** Among 20,495 adults with moderate or complex CHD (median age 33 years [IQR: 23-48 years]; 50% female; 10% non-Hispanic Black; 13% Hispanic; 42% urban residence; 52% complex CHD), 618 patients (3%) died. Among 5,916 participants at centers with validated care status ascertainment, 42% were out of care. Compared to adults in the least deprived neighborhoods, those in the highest SDI quintile (highest deprivation) had greater adjusted odds of mortality (OR, 1.61; 95% CI: 1.23-2.10 and being out of recommended care (OR 1.4; 95% CI: 1.17-1.69). In a sensitivity analysis restricted to participants with known insurance status, the association between SDI and mortality persisted after additional adjustment for insurance (OR 2.48; 95% CI: 1.59-3.86). Transportation- and housing-related domains showed the strongest associations with gaps in care, whereas unemployment, poverty and lower educational attainments showed the strongest associations with mortality. In regional analyses, the strongest association between SDI and mortality was in the Southern region of the US.

**Conclusions:** Area-level social deprivation was independently associated with increased odds of gaps in guideline-recommended cardiology care and mortality among adults with CHD. The social-risk domains most strongly associated with care gaps differed from those most strongly associated with mortality. These findings highlight the importance of incorporating social drivers of health into risk assessment and intervention strategies.

**Condensed abstract:** In the multicenter CHI-RON observational cohort of 20,495 adults with moderate or complex congenital heart disease, greater area-level social deprivation was independently associated with mortality and gaps in guideline recommended care. Adults in the highest versus lowest SDI quintile had greater adjusted odds for mortality (OR, 1.61; 95% CI: 1.23-2.10) and gaps in recommended cardiology care OR (1.4; 95% CI: 1.17-1.69). Transportation- and housing-related domains were most strongly associated with care gaps, whereas unemployment, poverty, and lower educational attainment were most strongly associate with mortality. These findings highlight the importance of incorporating social drivers of health into adult CHD risk assessment and intervention strategies.

## INTRODUCTION

Congenital heart disease (CHD) is the most common congenital anomaly,^1^ affecting approximately 1% of births annually.^2^ Advancements in diagnosis and treatment have resulted in a growing population of adults with CHD (ACHD), estimated to exceed 1.4 million individuals in the United States.^3^ Lifelong specialized cardiovascular follow-up is needed for most patients with CHD as specialized ACHD care is associated with improved survival and reduced morbidity.^4,5^ Given this evidence, the 2025 American Heart Association (AHA)/American College of Cardiology (ACC) guidelines for the management of ACHD recommends regular lifelong specialized care, especially for those with moderate or complex CHD.^6^

Despite these recommendations, gaps in recommended care persist. Approximately 42% of ACHD have a >3-year gap in cardiology care, with 8% having gaps beyond 10 years.^7^ These lapses in care contribute to adverse outcomes and are not experienced equally across populations. Racial, ethnic, and geographic disparities in ACHD care utilization and long-term outcomes have been well documented.^8,9^ For example, non-Hispanic Black patients with ACHD are less likely to have a cardiology follow-up appointment and continue to experience disproportionately higher mortality compared to non-Hispanic White patients.^10,11^

Increasing attention has focused on the role of social drivers of health (SDOH), or the conditions of the environment in which people are born, live, work, learn, play, worship, and age,^12^ in shaping cardiovascular outcomes and healthcare access. The combination of structural inequities (e.g., residential segregation, higher rates of out-of-school suspension, lower job earnings) and chronic disinvestment in historically marginalized communities contribute to social disadvantage, which in turn may influence access to specialized ACHD care and survival.^13^ Studies have demonstrated associations between individual level factors, including insurance status, socioeconomic status, educational attainment, and distance from ACHD specialty clinics, and both gaps in care and mortality among ACHD. ^14–16^

However, multiple gaps in the literature remain. Most prior SDOH studies have been limited by small sample sizes, single-center cohorts, geographically restricted populations, or narrow measures of social disadvantage, limiting generalizability and the ability to capture the multidimensional nature of the impact of social deprivation on patients with ACHD. The Congenital Heart Initiative: Redefining Outcomes and Navigation to Adult Centered Care (CHI-RON) study is a unique partnership between the National Patient-Centered Clinical Research Network (PCORnet®) and the Congenital Heart Initiative (CHI), a patient-powered registry of self-report measures.^15^ CHI-RON was established to address prior study limitations through creating a large, multicenter U.S. cohort of ACHD receiving care across diverse healthcare systems and geographic regions.

Using data from the CHI-RON observational cohort, we examined whether area-level social deprivation measured by the Social Deprivation Index (SDI) was associated with two outcomes: gaps in guideline recommended cardiology care for ACHD and ACHD mortality.^6,16^ We then evaluated whether individual SDI domains (i.e., poverty, education, access to a vehicle, renter-occupied housing, crowded housing, and employment) showed different patterns of association with these outcomes, which could potentially identify different modifiable pathways of social risk. While we hypothesized that greater area-level deprivation would be associated with both mortality and gaps in care, assessment of the contribution of individual SDI domains to these outcomes was exploratory.

## METHODS

### Study Design

The CHI-RON study is a multicenter longitudinal cohort of ACHD leveraging PCORnet® and the CHI. Using a validated computable phenotype, adults with CHD were identified from electronic health records (EHR) and administrative claims data across 13 U.S. health systems and 2 participating PCORnet® payer partners. CHI-RON integrates EHR, claims, and patient-reported outcomes to examine care patterns, healthcare utilization, SDOH, and long-term outcomes in adults with CHD. Detailed descriptions of the cohort design, computable phenotype development, data linkage procedures, and validation methods for CHI-RON have been published previously.^17^ The CHI-RON study and the participating sites was approved through an sIRB process through University of Utah/Trial Innovation Network (IRB # 00144050). For the present analysis, we performed a multicenter observational study using data from the CHI-RON observational cohort (EHR and administrative claims). Participating sites queried the PCORnet Common Data Model (version 6.1) for demographic, clinical, and geographic variables collected between January 1, 2015 and February 28, 2020. This study was approved by the University of Utah Institutional Review Board and all participating institutions. Reporting followed the Strengthening the Reporting of Observational Studies in Epidemiology (STROBE) guidelines.^18^

### Study Population

Eligible patients were adults aged 18 to 64 years with moderate or complex CHD identified using the International Classification of Disease Ninth and Tenth Revision (ICD-9/10) diagnosis codes and the validated CHI-RON computable phenotype. ACHD were classified according to the 2018 AHA/ACC guideline^19^ complexity categories using a previously described hierarchal algorithm.^17^ Patients with simple CHD lesions were excluded as the follow up recommendations (3-5 years) exceeded the utilized study period. Per the US Census Bureau, participating centers were grouped into four U.S. regions: West, Midwest, Northeast, and South.

### Covariates and Social Drivers of Health

Demographic variables included age, sex, race, ethnicity, insurance status, residential ZIP code, and geographic region. Race was categorized as White, Black or African American, and Other. The “Other” category included patients who were American Indian or Alaska Native, Native Hawaiian or Other Pacific Islander, Asian, or if more than one race was reported. Ethnicity was categorized as Hispanic or non-Hispanic.

Residential zip codes, the variable available within the PCORnet data extract, were used to determine county types and area-level social deprivation. County types were categorized as large urban, small urban, suburban, exurban, metro rural, and nonmetro rural.^20^ Social deprivation was measured using the Social Deprivation Index (SDI) score,^16^ a validated composite measure derived from seven census-based indicators: 1) people living in poverty, 2) people with < 12 years of education, 3) living in a single-parent household, 4) living in rented housing units, 5) living in overcrowded housing units, 6) households without a vehicle, and 7) of non-employed adults under 65 years of age. Higher SDI scores indicate greater neighborhood-level social deprivation. SDI scores were categorized into quintiles ranging from 1 (least deprived) to 5 (most deprived). ^21,22^ Insurance was categorized as government sponsored (Medicaid or Medicare), private, self-pay, other, or unknown. SDI and insurance status were examined as proxies for common SDOH.

### Congenital Heart Disease Complexity and Outcomes

CHD diagnoses were classified using the validated CHI-RON phenotype and assigned to lesion complexity categories as previously described.^17^ To facilitate analyses and reduce heterogeneity among moderate-complex lesions, diagnoses were grouped into three categories: moderate complexity; tetralogy of Fallot (TOF); and other complex CHD, including single ventricle physiology, hypoplastic left heart syndrome, transposition of the great arteries, and truncus arteriosus. TOF was examined as a distinct diagnostic category because it is among the most prevalent forms of complex congenital heart disease in adults and can be classified as either moderate or complex CHD under the 2018 ACC/AHA ACHD guidelines. Analyzing TOF separately allowed assessment of its potentially unique associations with outcomes while avoiding disproportionate weighting of a single lesion subtype within the heterogeneous moderate or complex CHD group.

Care status was defined according to 2018 AHA/ACC ACHD guideline recommendations and the previously validated CHI-RON care-status algorithm.^17^ Individuals with moderate CHD complexity were classified as out of care if they had no cardiology follow-up visit within 3 years before the index date as previously described.^17^ Individuals with complex TOF or other complex CHD were classified as out of care if they had no ACHD or cardiology follow-up within 2 years. ACHD providers were identified using Healthcare Provider Taxonomy Codes, Adult Congenital Heart Association (ACHA) provider directories, and site-specific provider validation procedures previously described.^17^ Analyses involving care status were limited to the three CHI-RON validation sites with high positive and negative predictive values for identification of both in-care and out-of-care patients.^17^

Mortality was defined by documentation of death or a disposition status of deceased or hospice within the PCORnet Common Data Model.

### Statistical Analysis

Descriptive analyses were conducted to evaluate differences in sociodemographic characteristics and CHD complexity across SDI score categories using chi-square tests for categorical variables and independent t-tests for continuous variables. When assumptions of normality were not met, nonparametric alternatives (e.g., Wilcoxon rank-sum test) were employed for continuous variables.

To ensure the validity of the “out of care” designation, a sensitivity analysis was conducted. Participating centers were asked to confirm the out-of-care status for a randomly selected subset of patients. Centers demonstrating a positive predictive value (PPV) exceeding 80% for correct out-of-care classification were retained for analyses involving this outcome.

Bivariable logistic regression models were used to examine associations between patient characteristics (sex, race, ethnicity, CHD complexity, insurance type, region of the U.S., and county type) and the outcomes of out-of-care status and mortality.

Multivariable mixed-effects logistic regression models were then fitted to evaluate the relationship between SDI quintiles and the outcomes of interest. Models adjusted for age, sex, and CHD complexity as fixed effects and included a random intercept for center to account for clustering by site. Subsequently, parallel multivariable mixed-effects models were constructed to assess the independent associations between each individual SDI component (e.g., poverty, education, single-parent household, etc.) and the outcomes of out-of-care status and mortality, adjusting for the same covariates and random effect’s structure.

Exploratory analyses evaluated the association of insurance status with study outcomes. Insurance was categorized as private, public insurance (Medicaid/Medicare), self-pay, or other. Because insurance status was unknown for a substantial proportion of participants, analyses incorporating insurance were restricted to participants with known insurance status and were considered sensitivity analyses. For mortality, a mixed-effects logistic regression model additionally adjusted for insurance status, age, sex, CHD complexity, and SDI quintile, with center included as a random effect. An insurance-adjusted sensitivity analysis was not performed for care status because it would have required further restriction of the validated care-status cohort to participants with known insurance status.

All analyses were conducted using SAS version 9.4 (SAS Institute Inc., Cary, NC), and statistical significance was defined as a two-sided p-value < 0.05.

## RESULTS

### Cohort Characteristics

The study cohort included 20,495 adults with moderate or complex CHD with a median age of 33 years (IQR, 23-48 years); 49.6% were female. Demographic and clinical characteristics stratified by SDI are presented in Table 1. Increasing neighborhood deprivation was associated with significant differences in race, ethnicity, geographical region, and county type. The proportion of Black patients increased from 2.8% in the least deprived quintile (SDI 1) to 22.8% in the most deprived quintile (SDI 5); similarly the proportion of Hispanic patients increased from 4.6% to 23.3% (p<0.001). ACHD residing in the most deprived neighborhoods were more likely to live in large urban counties and in the Northeast region, whereas those residing in less deprived neighborhoods were more frequently from suburban, exurban (more rural and less suburban counties near a large or mid-sized city), and rural counties. CHD complexity distributions varied modestly across SDI quintiles (p=0.05).

**Table 1.**
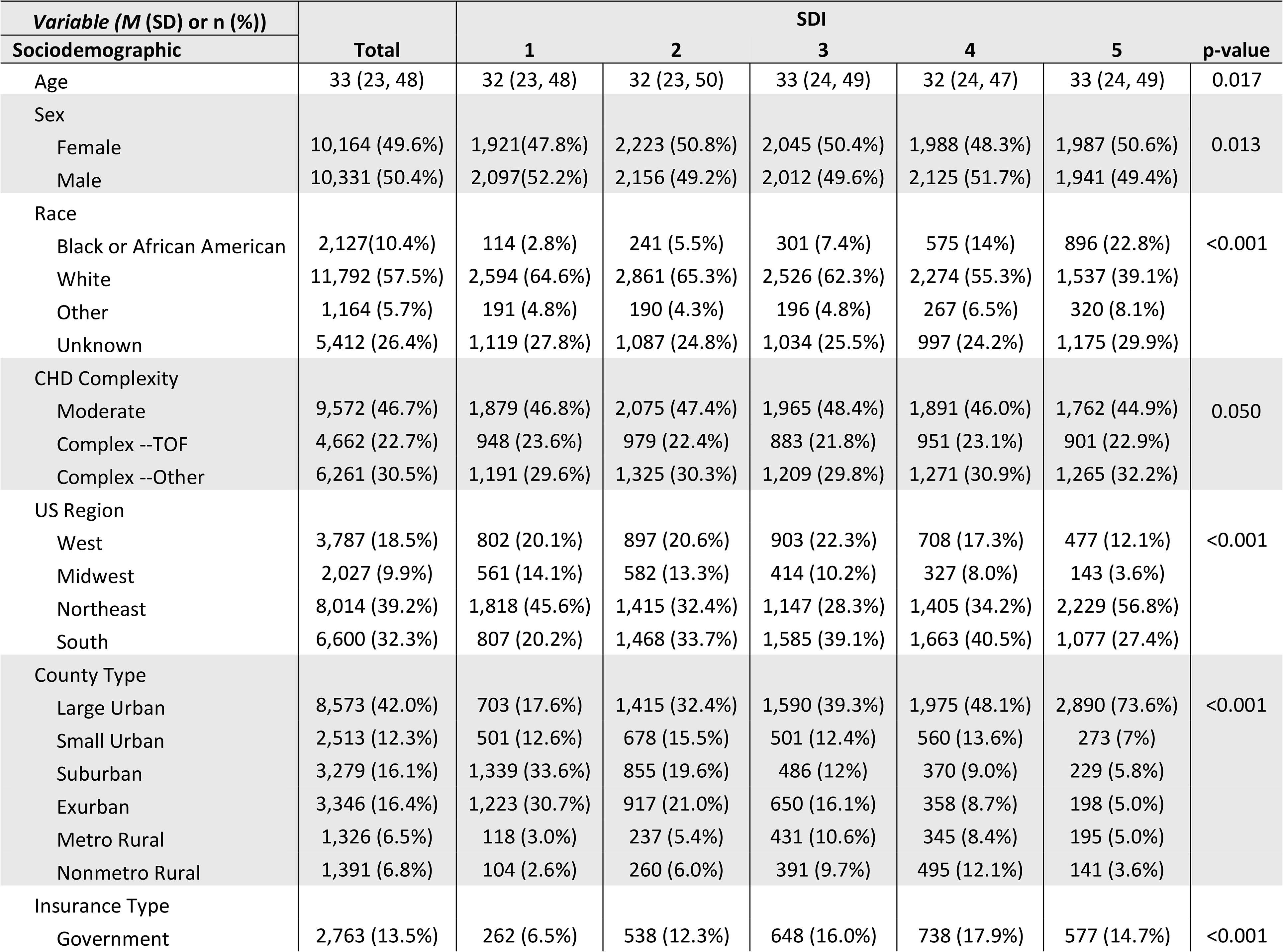
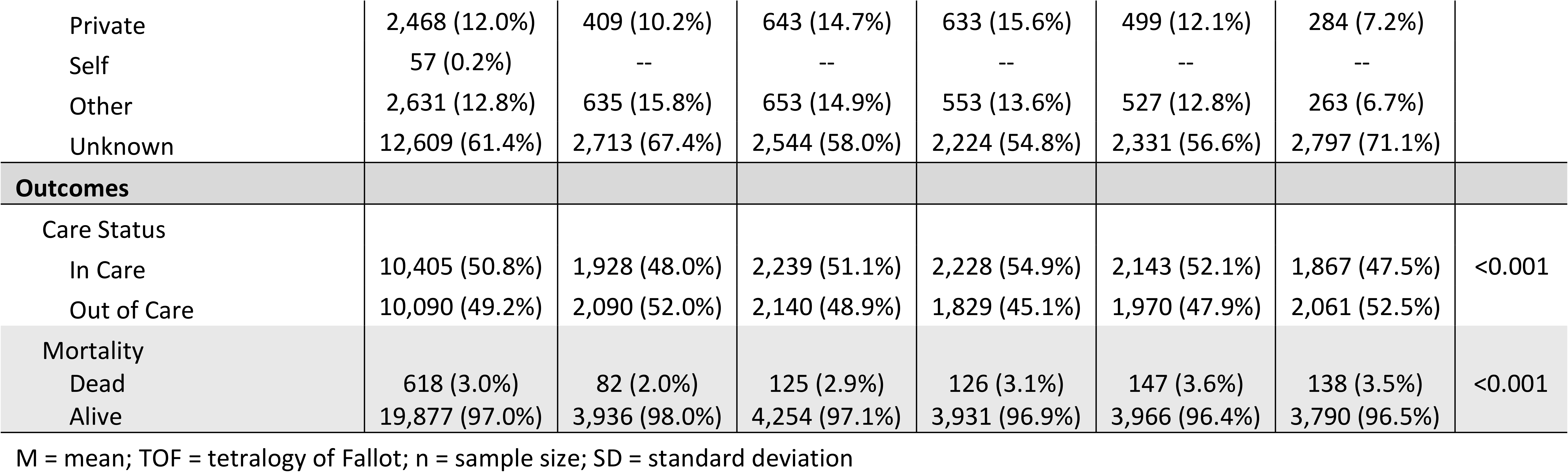
Sociodemographic and Medical Variables.

Both care status and mortality varied significantly across SDI quintiles (Table 2). Patients living in the most deprived neighborhoods had a higher prevalence of out-of-care status (52.5% versus 48%, p<0.001) and had a higher mortality rate (3.5% versus 2.0%; p<0.001) compared with those residing in the least deprived neighborhoods.

**Table 2.**
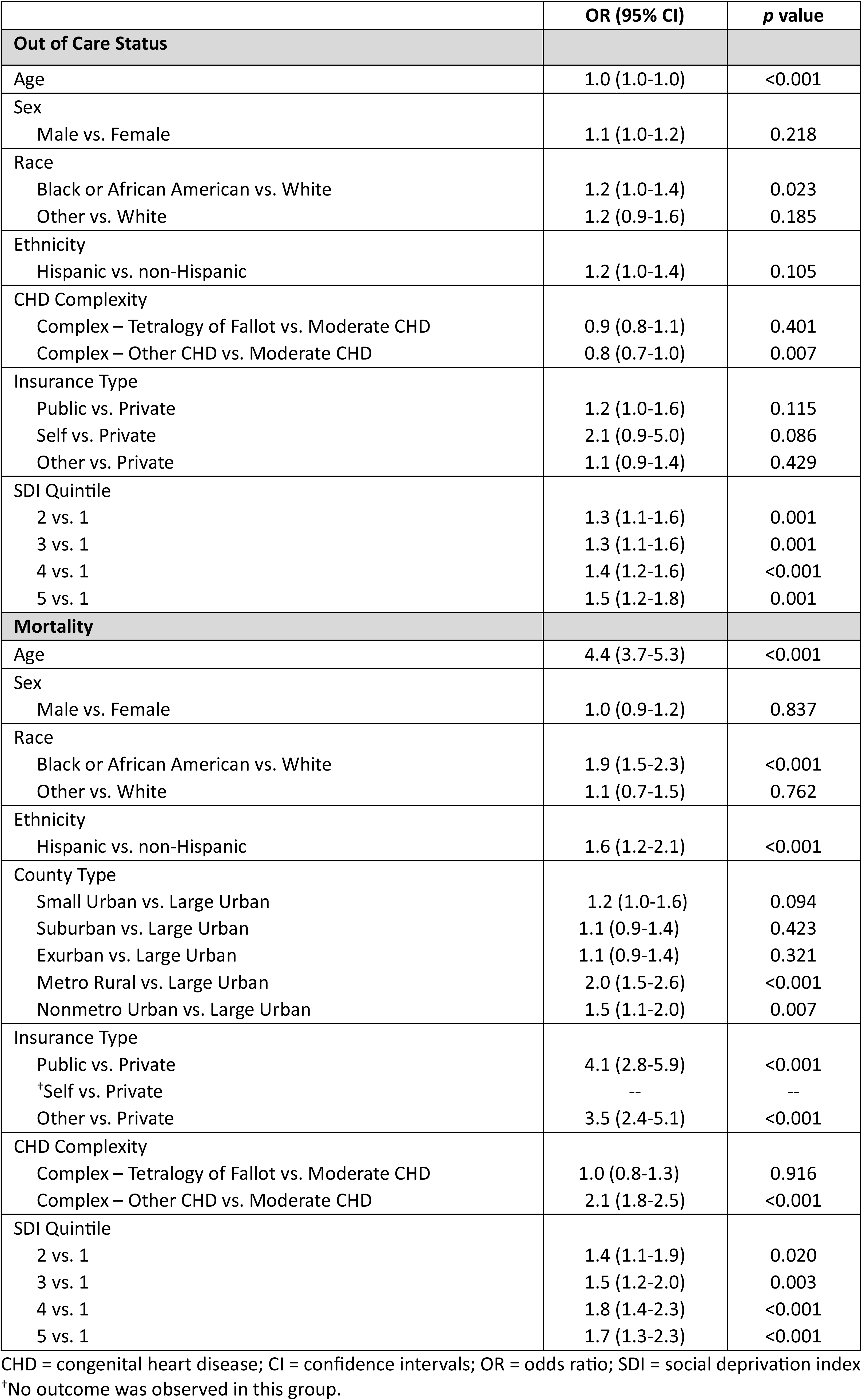
Bivariable Models for Out of Care Status and Mortality by Age, Sex, Race, Ethnicity, County Type, and Congenital Heart Disease Complexity, and Social Deprivation Index Quintiles.

Insurance status also differed across SDI quintiles (p<0.001). Among patients with known insurance information, public insurance was more common in higher-deprivation neighborhoods, whereas private insurance was less common with increasing deprivation (Table 1). However, insurance status was unavailable for 61.4% of the cohort, including more than half of patients within each SDI quintile.

### Sensitivity Analysis and Cohort for Out-of-Care Status

To ensure accurate classification of care status, a sensitivity analysis was performed across participating centers as part of the CHI-RON cohort validation. Three centers achieved a positive and negative predictive value exceeding 85% for identification of patients both in and out-of-care.^16^ These centers were used for the care status analysis, contributing 5,916 ACHD. Patient characteristics from the three validated centers compared with the remaining centers are shown in Appendix A. Although some statistically significant differences were observed, the distributions of age, sex, and overall social deprivation measures were broadly similar between centers used for the out of care analyses and the centers that were not. Patients from validated centers were more likely to have moderate-complexity CHD (52.3% vs. 44.4%).

### Association Between Social Deprivation and Mortality

In a bivariate analysis (Table 2), higher (more deprived) SDI quintiles were consistently associated with increased odds of mortality. Compared with patients in the least deprived quintile (1), mortality was significantly higher in SDI quintiles 2 through 5, with odds ratios ranging from 1.41 to 1.78. Older age (OR, 4.40; 95% CI, 3.67-5.28; p<0.001), Black race (OR, 1.89; 95% CI, 1.52-2.34; p<0.001), Hispanic ethnicity (OR, 1.59; 95% CI, 1.22-2.07; p<0.001), complex - other CHD (OR, 2.12; 95% CI, 1.78-2.54; p<0.001), and residence in metro rural and nonmetro rural counties were also associated with higher mortality risk. In bivariable analysis, compared with private insurance, public insurance (OR, 4.07; 95% CI, 2.82–5.87) and other insurance (OR, 3.51; 95% CI, 2.42–5.11) were associated with higher odds of mortality.

In a multivariable mixed-effects model adjusting for age, sex, CHD complexity, and center, social deprivation remained independently associated with mortality (Figure 1A). Compared with patients living in the least deprived neighborhoods, those residing in SDI quintile 4 had 65% greater odds of mortality (OR, 1.65; 95% CI, 1.27-2.15; p=0.0002), and similarly those residing in SDI quintile 5 had 61% greater odds of mortality (OR, 1.61; 95% CI, 1.23-2.10; p=0.0005).

**Figure 1.**
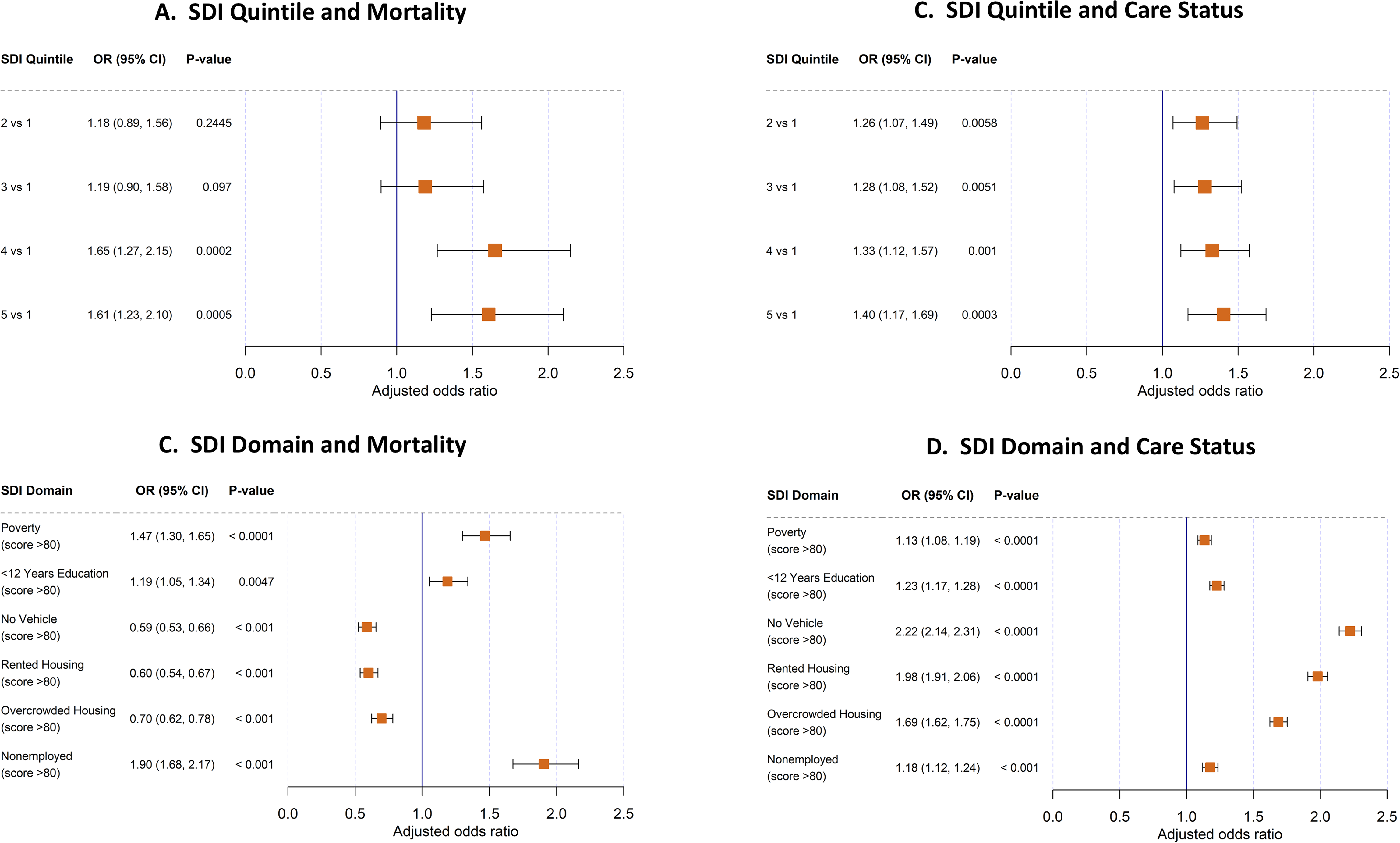
Forest plot demonstrating multivariable mixed effect models on SDI quintiles on (A) mortality and (B) out of care status and SDI domain association with (C) mortality and (D) out of care status adjusting for age, sex, CHD complexity, and center.

In an exploratory sensitivity analysis restricted to participants with known insurance status, the association between greater SDI and mortality remained after additional adjustment for insurance. Compared with SDI quintile 1, adjusted odds ratios for mortality were 1.62 (95% CI, 1.04–2.51), 1.78 (95% CI, 1.15–2.75), 2.00 (95% CI, 1.31–3.08), and 2.48 (95% CI, 1.59–3.86) for SDI quintiles 2 through 5, respectively (Figure 2).

**Figure 2:**
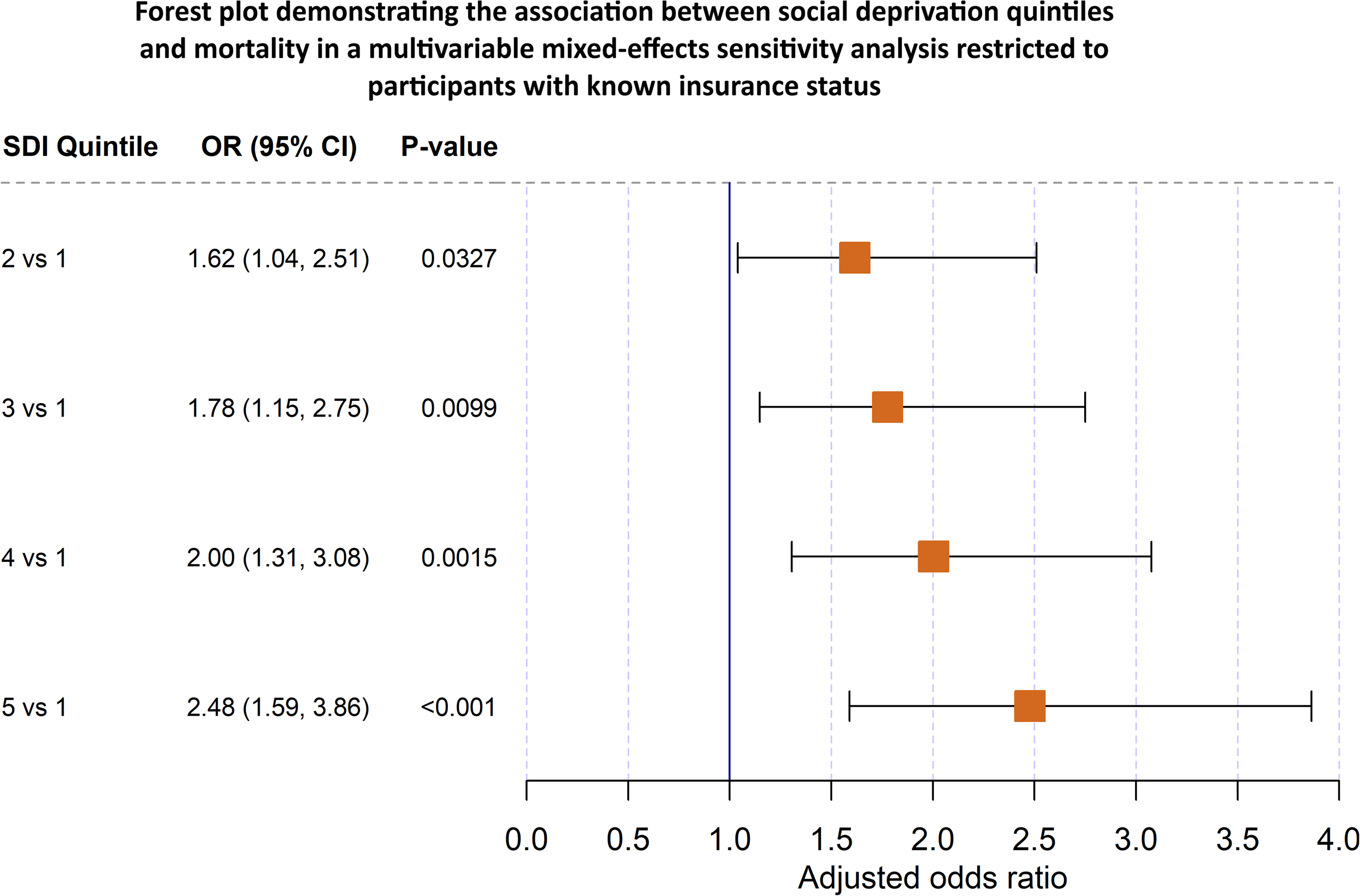
Forest plot demonstrating the association between social deprivation quintiles and mortality in a multivariable mixed-effects sensitivity analysis restricted to participants with known insurance status.

### Associations between Social Deprivation and Out-of-Care Status

In a bivariable mixed effects analysis, greater social deprivation was associated with progressively greater odds of being out of care (Table 2). Compared with patients residing in the least deprived neighborhoods, odds of being out of care progressively increase at each SDI quintile from 2 (OR, 1.32; 95% CI, 1.12-1.55) through SDI quintile 5 (OR, 1.48; 95% CI, 1.23-1.77), as compared to quintile 1. Older age (OR, 1.018 per year; 95% CI, 1.015-1.020; p<0.001) and Black race (OR, 1.21; 95% CI, 1.03-1.41; p=0.023) were also associated with increased odds of being out of care. Patients with complex CHD were 16% less likely to be out of care than those with moderate CHD (OR, 0.84; 95% CI, 0.74-0.95; p=0.007). Insurance status was not significantly associated with out-of-care status in bivariable analyses

In multivariable mixed-effects models adjusting for age, sex, CHD complexity, and center, social deprivation remained independently associated with out-of-care status (Figure 1B). Relative to patients in SDI quintile 1, those residing in SDI quintiles 2 through 5 had significantly higher odds of being out of care, with the greatest effect observed in SDI quintile 5 (OR, 1.40; 95% CI, 1.17-1.69; p=0.0003).

### Regional Variation in Outcomes

Regional analysis revealed geographical heterogeneity in the relationship between social deprivation and outcomes (Table 3). Among patients in the South, increasing SDI was associated with progressively greater odds of mortality. Compared with patients in the least deprived quintile, odds of mortality increased from 1.85 in SDI quintile 2 to 2.57 in SDI quintile 5 (p < 0.05). No significant associations between SDI and mortality were observed in the Northeast, Midwest, or West.

**Table 3.** Multivariable Association Between Social Deprivation Index (SDI) and Receipt of Recommended Care and Mortality Stratified by Region.

|  | **OR (95% CI)** | ***p* value** |
|---|---|---|
| **Mortality** |  |  |
| Midwest |  |  |
| 2 vs. 1 | 0.9 (0.4-2.0) | 0.716 |
| 3 vs. 1 | 1.4 (0.7-3.0) | 0.376 |
| 4 vs. 1 | 1.0 (0.4-2.3) | 0.961 |
| 5 vs. 1 | 1.6 (0.7-4.0) | 0.266 |
| South |  |  |
| 2 vs. 1 | 1.8 (1.1-3.1) | 0.023 |
| 3 vs. 1 | 2.1 (1.3-3.5) | 0.005 |
| 4 vs. 1 | 2.2 (1.3-3.6) | 0.003 |
| 5 vs. 1 | 2.6 (1.5-4.3) | <0.001 |
| Northeast |  |  |
| 2 vs. 1 | 1.1 (0.7-1.7) | 0.796 |
| 3 vs. 1 | 0.8 (0.6-1.3) | 0.356 |
| 4 vs. 1 | 1.3 (0.8-2.0) | 0.272 |
| 5 vs. 1 | 1.0 (0.7-1.6) | 0.830 |
| West |  |  |
| 2 vs. 1 | 1.2 (0.5-2.7) | 0.738 |
| 3 vs. 1 | 0.8 (0.3-2.2) | 0.680 |
| 4 vs. 1 | 1.1 (0.4-3.0) | 0.820 |
| 5 vs. 1 | 0.7 (0.1-3.1) | 0.598 |

Exploratory region-stratified analyses demonstrated some geographic variation in the association between SDI and out-of-care status (Appendix A). Significant associations were observed in selected SDI categories within the South and Northeast, whereas no significant associations were identified in the Midwest. Regional analyses were limited by out-of-care status only being evaluated in the subset of centers that met validation criteria, and interpretation should therefore be considered exploratory.

### SDI Domain Analysis

After adjusting for age, CHD complexity, and sex, all SDI domains were associated with greater odds of being out of care with areas characterized by a higher proportion of households without a vehicle showing the strongest association (OR 2.22, 95% CI 2.14-2.31), followed by renter-occupied housing (OR 1.98, 95% CI 1.91-2.06) and housing overcrowding (OR 1.69, 95% CI 1.62-1.75) (Figure 1D). Similar for mortality, all SDI domains were associated with greater odds of mortality with neighborhood unemployment (OR 1.90, 95% CI 1.68-2.17), poverty (OR 1.47, 95% CI 1.30-1.65), and lower educational attainment (OR 1.19, 95% CI 1.05-1.34) having the strongest associations (Figure 1C).

## Discussion

In this multicenter cohort of more than 20,000 ACHD, higher area-level social deprivation was independently associated mortality and with gaps in guideline-recommended cardiology care after adjustment for age, sex, CHD complexity, and center effects. Three key findings emerged. First adults with CHD residing in the most deprived areas had greater adjusted odds of mortality that those in least deprived areas. Second, greater deprivation was also associated with being out of recommended care. Third, the individual SDI domains most strongly associated with care gaps differed from those most strongly associated with mortality, suggesting that social drivers of health affect outcomes through multiple pathways and not just CHD complexity alone.

A particularly notable finding was the independent association between social deprivation and mortality. Although socioeconomic disparities in cardiovascular mortality have been documented, relatively little is known about the relationship between neighborhood disadvantage and survival among ACHD.^22,23^ To our knowledge, this is the first large multicenter study demonstrating that area-level social deprivation is associated with increased mortality in ACHD. The association between greater social deprivation and mortality persisted in a sensitivity analysis restricted to participants with available insurance data and additionally adjusting for insurance status. However, substantial missing insurance data limit the generalizability of this finding and preclude definitive conclusions regarding the independent contribution of insurance.

The bivariate analysis also demonstrated that patients residing in metro rural and nonmetro rural communities experienced higher mortality than those living in large urban areas. Prior national analyses have similarly identified rural residence as an independent risk factor for CHD mortality with no evidence of improvement since 2009.^8,9^ Higher levels of poverty, unemployment, transportation barriers, and reduced access to specialized ACHD care may contribute to these differences. Our observation that poverty and unemployment were among the strongest neighborhood-level domain predictors of mortality provides further support for the hypothesis that social and economic disadvantage may be an important mechanism linking rural residence to worse ACHD outcomes.

Another observation is the SDI level domains that were associated with receipt of recommended care differed from those associated with mortality. Transportation and housing-related indicators, including lack of vehicle access, renter-occupied housing, and crowding, demonstrated the strongest associations with out-of-care status. In contrast, poverty, unemployment, and lower educational attainment were more strongly associated with mortality. These findings suggest that different domains of the SDI appear to influence different aspects of care access and outcomes for ACHD. Transportation barriers and housing instability may primarily impair an individual’s ability to access and maintain specialized follow-up care, whereas markers of economic disadvantage may have broader effects on long-term health, healthcare utilization, self-management, and survival. Insurance was not significantly associated with out-of-care status in bivariable analyses and was not included in the multivariable model because substantial missing insurance data would have further restricted the validated care-status cohort.

Based on these findings, we propose a conceptual framework in which different domains of social deprivation influence ACHD outcomes through complementary pathways (Figure 3). The first pathway is a CARE-access pathway, in which transportation limitations, housing instability, insurance status, and competing social demands create barriers to maintaining lifelong specialized ACHD follow-up. The second is a SOCIOECONOMIC-risk pathway, in which poverty, unemployment, and lower educational attainment contribute to poorer health status, delayed care seeking, and increased mortality risk. While these observational data do not establish causality, the framework suggests that different interventional strategies may be needed to modify long-term outcomes in ACHD.

**Figure 3:**
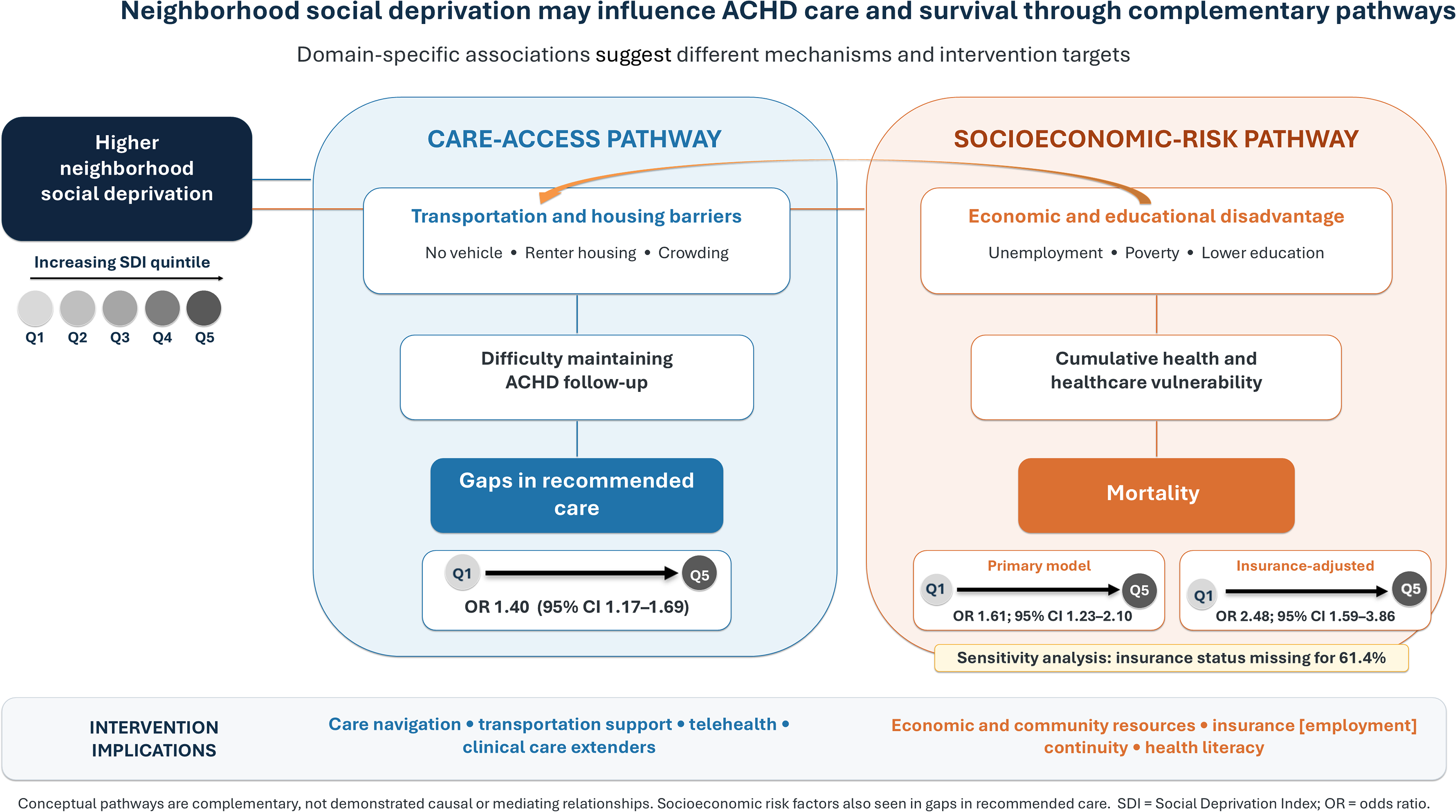
Area-level social deprivation may influence ACHD Care and survival through complementary pathways with domain specific associations suggesting different mechanisms and intervention targets.

Further contributing to this framework was the inverse association between several housing related SDI measures and mortality. Although higher rates of renter occupancy, housing crowding, and lack of vehicle ownership were associated with greater odds of being out of care, these factors were associated with lower mortality. There may be several explanations for this finding. Communities with higher rates of renting and crowding are frequently located in metropolitan areas with closer proximity to tertiary medical centers, emergency services, and specialized ACHD programs. Individuals living in these areas may benefit from greater access to specialized care during acute illness and emergencies. Additionally, because SDI components are measured at the area-level rather than individual level, circumstances related to individual level factors such as access to healthcare resources may be additional confounders.

Regional analyses also suggest that the impact of social deprivation may be variable by geographic location. The association between increasing SDI and mortality was most pronounced in the South, where progressively higher odds of death were observed across SDI quintiles. Our regional findings complement recent national data from the Global Burden of Disease data demonstrating a strong inverse relationship between state-level median household income and ACHD mortality, with higher mortality observed in states with lower income levels.^24^ In particular, the concentration of poverty, higher rates of uninsurance, unemployment, and delayed adoption of Medicaid expansion across many Southern states may partially explain why associations between social deprivation and mortality were strongest in this region. Future studies should examine whether factors that are downstream from state and federal level policy decisions (e.g. Medicaid expansion, insurance continuity, etc.) modify the relationship between social deprivation and ACHD outcomes.

Current ACHD care models are primarily focused on lesion complexity and clinical risk. Our results suggest that social risk should, rather than being adjusted for, be included in the model when identifying patients at greatest risk for lapses in care and adverse outcomes, which is consistent with other recent work.^25,26^ Patients at risk for care gaps may benefit from transportation assistance, telehealth programs, care navigation services, co-managed care, and other strategies that reduce barriers to specialty follow-up. In contrast, interventions aimed at reducing mortality may require broader approaches that address economic insecurity, unemployment, educational barriers, and access to community resources. Incorporating structured assessment of SDOH into ACHD care may facilitate more targeted and effective interventions and access to care. Developing local, state and federal policies and community partnerships that assist in addressing these structural and individual factors will be important to address differential outcomes.

Study strengths include the multicenter design, large geographically diverse cohort, validated ACHD computable phenotype, and the use of a comprehensive measure of area-level deprivation. There are several limitations, however. First, SDI reflects area-level characteristics rather than individual socioeconomic circumstances and may therefore incompletely capture individual social risk. Second, care-status analyses were limited to centers that met predefined validation thresholds, which may reduce generalizability of findings related to out-of-care status. Third, substantial missing insurance data limited assessment of insurance as an individual-level social driver of health. The association between greater social deprivation and mortality persisted after additional adjustment for insurance among participants with available data, although missingness limits interpretation. For care status, substantial missing insurance data and restriction to the validated-center cohort limited assessment of the independent contribution of insurance to gaps in care. Fourth, mortality was ascertained from participating health-system data in the PCORnet Common Data Model rather than linkage to a national death registry; deaths occurring outside participating systems may therefore have been missed. Lastly, area-level measures were derived from residential zip codes which may not capture socioeconomic variation within those zip code regions.

In conclusion, area-level social deprivation was independently associated with both mortality and gaps in guideline-recommended care among ACHD. The SDI domains associated with access to care differ from those associated with mortality, suggesting that social disadvantage influences outcomes through complementary but distinct pathways. These findings support the incorporation of SDOH into ACHD risk assessment to help identify patients at risk for adverse long-term outcomes and provides a framework for developing targeted interventions aimed at improving both care engagement and survival.

## Data Availability

Aggregated data are available on request and approval of the study team. More information can be found on CongenitalHeartInitiative.com

## Abbreviations list

ACHD: adult congenital heart disease
ACC: American College of Cardiology
AHA: American Heart Association
CHD: congenital heart disease
CHI: Congenital Heart Initiative
CHI-RON: Congenital Heart Initiative: Redefining Outcomes and Navigation to Adult Centered Care
CI: confidence interval
EHR: electronic health record
ICD-9/10: International Classification of Disease Ninth and Tenth Revision
OR: odds ratio
PCORnet®: National Patient-Centered Clinical Research Network
SDI: Social Deprivation Index
STROBE: Strengthening the Reporting of Observational Studies in Epidemiology
TOF: tetralogy of Fallot

## Notes

### Competing Interest Statement

The authors have declared no competing interest.

### Clinical Trial

The study was registered on ClinicalTrials.gov (ID# # NCT05185232).

### Author Declarations

The CHI-RON study and the participating sites was approved through an sIRB process through University of Utah/Trial Innovation Network (IRB # 00144050).

